# Non-invasive spectroscopic measurement of local tissue water in geriatric inpatients: a feasibility study

**DOI:** 10.64898/2026.12.23.26371349

**Authors:** Barbara Kumlehn, Simone Brefka, Vanessa Haug, Oliver Fugger, Markus Wagner, Sven Schönfelder, Franziska Wolf, Filippo Maria Verri, Alwin Kienle, Michael Denkinger

## Abstract

**Background:** Hydration and volume assessment is challenging in geriatric inpatients. Spectroscopy may provide information on local tissue water, but its clinical performance remains uncertain.

**Aims:** To assess the feasibility of repeated bedside non-invasive spectroscopic measurements and explore associations with hydration-, volume-, and body-composition-related parameters.

**Methods:** Twenty geriatric inpatients aged ≥ 60 years with clinical signs of dehydration or fluid overload were included. A near-infrared spectroscopic system was used to derive local tissue water values. Measurements were performed three times daily over seven days at the forearm and at one additional site (clavicular region or leg). Comparison parameters included anthropometry, bioelectrical impedance analysis, inferior vena cava ultrasound, saliva osmolarity, and serum osmolality. Daily mean sensor values were analyzed using Spearman correlations with participant-bootstrap intervals and linear mixed-effects models separating within- and between-person associations.

**Results:** Repeated bedside measurements could be integrated into the inpatient routine. Twenty of 23 enrolled patients contributed 840 sensor measurements, aggregated into 280 participant-day-site observations. Mean values were 35.0% at clavicular region, 54.1% at the forearm, and 63.4% at the leg. Forearm values correlated inversely with body weight (rho = −0.67; 95% CI −0.83 to −0.34) and positively with relative total body water (rho = 0.64; 95% CI 0.28 to 0.8). Associations were mainly between participants; within-person associations with comparator changes were inconclusive.

**Discussion:** Anatomical site and body composition appear to influence spectroscopic tissue water values. The observed associations do not establish responsiveness to changes in hydration or volume status.

**Conclusions:** Repeated non-invasive spectroscopic measurements of local tissue water were feasible in the analyzed cohort. The method may provide complementary information alongside established clinical, laboratory, and ultrasound-based assessments. Reproducibility, responsiveness, safety, and clinical utility require further evaluation.

**Trial registration:** DRKS00034661, registered on 7 April 2025

## 1 Introduction

Disturbances of hydration and volume status are common in older adults and represent a clinically relevant challenge in geriatric medicine [2, 6, 17, 22]. Both dehydration and fluid overload may occur in this population and are often related to age-associated changes in body composition, multimorbidity, impaired renal regulation, reduced thirst perception, and limited cognitive or functional reserves [5, 17, 22]. In hospitalized geriatric patients, these disturbances may contribute to adverse outcomes such as falls, delirium, acute kidney injury, prolonged hospital stay, functional decline, and increased morbidity and mortality [7, 8, 17, 22].

Reliable assessment of hydration and volume status remains difficult in clinical practice [5, 13]. Commonly used methods provide relevant but incomplete information because they reflect different compartments and aspects of hydration or volume status [5, 13, 16, 22]. Body weight is easy to obtain but is influenced by nutritional status, muscle mass, edema, and other confounding factors [2, 22]. Bioelectrical impedance analysis may estimate total and extracellular body water, but its interpretation can be affected by body composition, edema, electrode placement, and measurement conditions [4, 15]. Serum osmolality is useful for identifying hyperosmolar dehydration [13, 17], whereas ultrasound assessment of the inferior vena cava primarily reflects intravascular filling conditions [16, 19]. Saliva osmolarity represents another approach to hydration assessment, but its clinical use is not yet well established [1, 9]. Overall, these methods are complementary rather than interchangeable, and no single parameter captures all aspects of hydration, local tissue water, and intravascular volume in geriatric inpatients [5, 13, 16, 22].

Optical spectroscopic methods, particularly in the near-infrared range, have gained interest as non-invasive approaches for assessing tissue composition and water content [10–12]. Because water has characteristic absorption features in the near-infrared spectrum, spectroscopic measurements may provide information on local tissue water [11, 12]. Such approaches are of particular interest in geriatric care, as they are non-invasive, repeatable, and suitable for bedside use [3, 11, 12]. However, evidence from clinical inpatient settings remains limited, and data in frail or multimorbid geriatric patients are still sparse [3, 10–12].

This study aimed to evaluate the feasibility of repeated non-invasive spectroscopic measurements of local tissue water in geriatric inpatients and to explore associations with established hydration-, volume-, and body-composition-related comparison parameters.

## 2 Methods

### 2.1 Study design and participants

This prospective single-center feasibility study was conducted as part of the AquaHumana project in a geriatric inpatient setting. Participants were recruited from acute geriatric wards and inpatient geriatric rehabilitation at AGAPLESION Bethesda Clinic Ulm, Germany. Recruitment and data collection took place between September 24, 2024, and February 28, 2025.

Eligible patients were aged 60 years or older and showed signs of dehydration or fluid overload based on medical history and clinical evaluation by a physician. Exclusion criteria were inability to provide informed consent, insufficient communication ability to participate in the study procedures, and palliative care with an estimated life expectancy of less than three months.

The study was designed as a feasibility study. Therefore, no formal sample size calculation was performed. The sample size was chosen pragmatically to assess the feasibility of repeated bedside measurements in geriatric inpatients and to provide preliminary data for a subsequent validation study.

The spectroscopic measurement system was a non-CE-marked investigational device and was used only for research purposes under Article 82 of the European Medical Device Regulation. The study was approved by the Ethics Committee of Ulm University (No. 111/24) and retrospectively registered in the German Clinical Trials Register on 7 April 2025 (DRKS00034661). All participants provided written informed consent before study participation.

### 2.2 Measurements

Local tissue water was measured using a prototype near-infrared spectroscopic measurement system developed within the AquaHumana project. The system consisted of a sensor head equipped with infrared light-emitting diodes (LEDs), an integrated spectrometer and an electronic unit for data acquisition and processing. The sensor head was applied to the skin and connected by cable to a stationary unit for data storage and processing. The measurement principle was based on spatially resolved diffuse reflectance spectroscopy. During measurement, light in the wavelength range of 850-1000 nm was irradiated into the tissue and the scattered and reflected light was detected in a wavelength-resolved manner. In this spectral range, water exhibits characteristic absorption features [11, 12]. The optical model was developed using Monte Carlo simulations of light propagation in multilayer tissue, accounting for wavelength-dependent absorption and scattering. An inverse modelling approach was used to estimate the local tissue water fraction (c_wat) from the measured diffuse reflectance spectra. Values were expressed on a scale from 0 to 1 and multiplied by 100 for presentation as percentages.

A contact medium was used to improve optical coupling between the sensor and the skin. Before each measurement series, a reference measurement was performed using a silicone-based calibration phantom to verify sensor functionality and spectral stability.

Data collection was performed over seven consecutive study days. Spectroscopic tissue water measurements were planned three times daily. Measurements were obtained at the forearm in all participants and at one additional anatomical site, either the clavicular region or the leg, depending on clinical feasibility, accessibility, and patient tolerance.

Clinical signs of hydration and volume status were assessed daily, and relevant medication, particularly volume-modifying medication such as diuretics, was documented throughout the study period. Comparison parameters included anthropometric measurements, bioelectrical impedance analysis, ultrasound assessment of the inferior vena cava, saliva osmolarity, and serum osmolality. Anthropometric parameters included body weight, body mass index, upper arm circumference, and calf circumference. Body composition was assessed using bioelectrical impedance analysis (BIACORPUS RX 4004M; MEDI CAL HealthCare GmbH, Germany), including total body water, total body water relative to body weight, extracellular water, and the extracellular-to-total body water ratio.

Ultrasound assessment of the inferior vena cava was performed using a portable ultrasound system (Philips Sparq) with a convex transducer. The Cava Index was calculated from the respiratory variation in inferior vena cava diameter [16, 19].

Saliva osmolarity (mOsm/L) was measured using the MX3 LAB point-of-care system (MX3 Diagnostics), with saliva samples collected directly from the tongue using disposable test strips [1]. Serum osmolality (mOsm/kg) was obtained from routine clinical blood sampling where available.

Bioelectrical impedance analysis, Cava Index assessment, and saliva osmolarity measurements were planned for every three days (T0, T3, and T6). Anthropometric measurements and clinical assessments were performed daily. Frailty was assessed using the Clinical Frailty Scale [20, 21]. The schedule of spectroscopic measurements and comparison assessments is summarized in Fig. 1.

**Figure 1.**
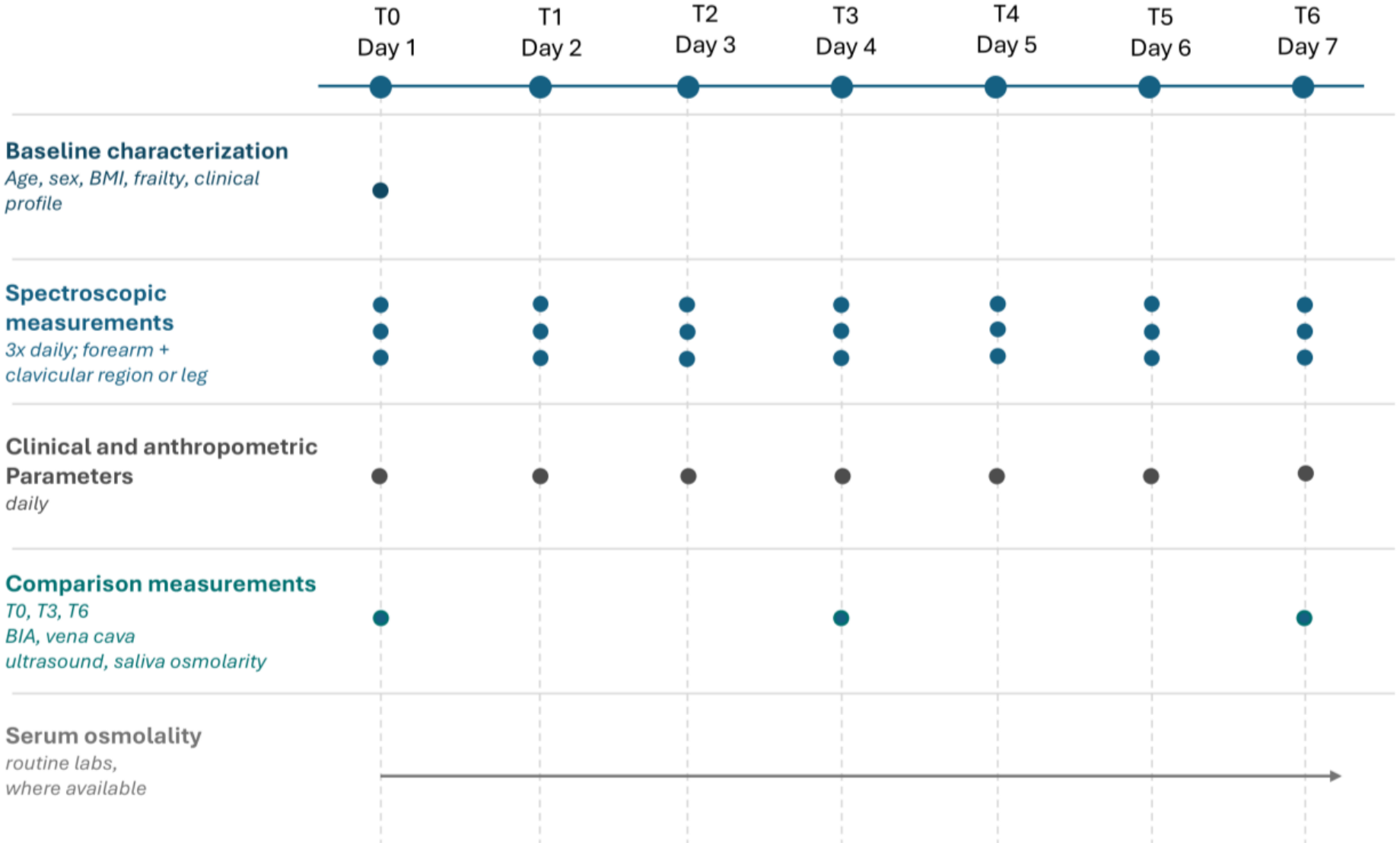
Study design and measurement workflow. The figure summarizes the measurement workflow and schedule of assessments over the seven-day observation period. Baseline characterization was performed at T0. Spectroscopic c_wat measurements were planned three times daily at the forearm and at one additional anatomical site, either the clavicular region or the leg. Clinical and anthropometric parameters were assessed daily. Bioelectrical impedance analysis, vena cava ultrasound, and saliva osmolarity measurements were planned at T0, T3, and T6. Serum osmolality was obtained from routine laboratory testing where available. **Abbreviations:** BIA, bioelectrical impedance analysis; c_wat, spectroscopic tissue water value; T, study day.

### 2.3 Statistical analysis

Descriptive statistics summarized baseline participant characteristics, measurement availability, and spectroscopic tissue water values. Continuous variables are reported as mean ± standard deviation and, where informative, median; categorical variables are reported as counts and percentages. Baseline characteristics were assessed at T0, except that serum osmolality was derived from the first available measurement.

Spectroscopic tissue water values (c_wat) were expressed as percentages. Morning, midday, and evening measurements were averaged within each participant, study day, and anatomical site before comparison with the corresponding clinical measurements from the same participant and study day. All seven study days (T0-T6) were included. For regression analyses, c_wat values were logit-transformed to account for their bounded scale. Associations between spectroscopic tissue water values and comparison parameters were first explored using Spearman correlation analyses. Spearman correlations were calculated from matched participant-day observations. Percentile 95% confidence intervals were obtained by resampling participants with replacement and retaining their available observations, accounting for clustering.

Separate linear mixed-effects models were fitted for each continuous comparator, with logit-transformed daily mean c_wat as the outcome, a participant-specific random intercept, and study day as a numeric fixed effect. Each comparator was decomposed into its participant-specific mean (between-person component) and the deviation from that mean (within-person component). Components were standardized using their model-specific standard deviations. Forearm measurements were used for the main comparator analyses, as this site was assessed in all participants.

Comparator models without clinical covariate adjustment were supplemented by models adjusted for sex, Clinical Frailty Scale (CFS), and baseline body mass index (BMI). BMI was omitted from body-weight models because of their mathematical relationship. The numerical CFS score was modeled as a linear predictor per scale point. Upper arm circumference was evaluated only in models without these additional covariates, because of its close relationship with body mass index. Serum osmolality was analyzed using all available matched values, regardless of T0 availability, with within-/between-person decomposition; participants with a single serum value provided no within-person serum contrast.

Group-level change was summarized descriptively using standardized response means (SRMs), calculated as the mean within-participant change from T0 divided by the standard deviation of those changes [14]. The SRMs reported in Supplementary Table 3 were calculated on the logit(c_wat) scale. Analyses were based on available measurements. No imputation of missing data was performed.

All statistical analyses were performed using R (version 4.6.0; R Core Team) with RStudio (version 2026.04), using the packages *lme4/lmerTest* for restricted-maximum-likelihood mixed models, *broom*.*mixed* for coefficient summaries, and *emmeans* for estimated marginal means and contrasts. Figures were also prepared using R with RStudio.

## 3 Results

### 3.1 Study population and feasibility

Overall, 23 patients were enrolled. Three patients were not included in the final analysis: one because of technical failure without usable sensor data and two because of early transfer resulting in incomplete data collection. The final analysis sample included 20 participants.

The mean age was 82.1 ± 7.6 years, and 10 participants were female. The study population showed heterogeneous body composition, with a mean body weight of 80.9 ± 25.1 kg and a mean body mass index of 28.9 ± 8.8 kg/m^2^. The mean Clinical Frailty Scale score was 5.5 ± 0.9, with scores ranging from 4 to 7 (vulnerable to severely frail). Participant characteristics and first available comparator values are shown in Table 1.

**Table 1.** Participant characteristics and first available comparator measurements.

| **Parameter** | **Mean ± SD or n (%)** | **Median** |
|---|---|---|
| **Participants, n** | 20 |  |
| Age, years | 82.1 ± 7.6 | 84.0 |
| Sex, female | 10 (50.0) | – |
| Sex, male | 10 (50.0) | – |
| Height, cm | 167.3 ± 7.5 | 169 |
| Body weight, kg | 80.9 ± 25.1 | 79.5 |
| Body mass index, kg/m<sup>2</sup> | 28.9 ± 8.8 | 27.8 |
| Clinical Frailty Scale (CFS) | 5.5 ± 0.9 | 5.5 |
| Upper arm circumference, cm | 27.9 ± 5.2 | 30.0 |
| Calf circumference, cm | 36.7 ± 7.1 | 37.0 |
| Total body water (TBW), L | 44.9 ± 13.0 | 43.1 |
| TBW, % body weight | 57.2 ± 12.5 | 56.1 |
| Extracellular water (ECW), L | 26.5 ± 6.6 | 25.6 |
| ECW/TBW, % | 59.8 ± 7.7 | 59.0 |
| Cava Index, % | 37.6 ± 18.6 | 33.0 |
| Saliva osmolarity, mOsm/L | 133.1 ± 55.4 | 132.0 |
| Serum osmolality, mOsm/kg | 301.8 ± 18.8 | 300.0 |

*Values are presented as mean ± standard deviation, median, or n (%), as appropriate. Baseline characteristics and comparison parameters were assessed at T0, except for serum osmolality, for which the first available measurement was used.*
***Abbreviations:*** *BMI, body mass index; CFS, Clinical Frailty Scale; ECW, extracellular water; SD, standard deviation; TBW, total body water.*

Overall, 840 spectroscopic tissue water measurements were available. Forearm measurements were available in all participants, resulting in 420 measurements.

Clavicular region measurements were available in 11 participants and leg measurements in 9 participants. Bioelectrical impedance analysis was available in all participants, with 60 measurement time points. The Cava Index was available in 59 measurements, saliva osmolarity in 58 measurements, and serum osmolality in 30 measurements from 17 participants. Measurement availability is summarized in Table 2.

**Table 2.** Measurement availability.

| **Parameter** | **Participants with data** | **Measurements** |
|---|---|---|
| **Measurement availability** |  |  |
| Spectroscopic measurements, total | 20/20 | 840 |
| Forearm measurements | 20/20 | 420 |
| Clavicular region measurements | 11/20 | 231 |
| Leg measurements | 9/20 | 189 |
| Body weight, BMI, and circumference measurements | 20/20 | 140 |
| Bioelectrical impedance analysis | 20/20 | 60 |
| Cava Index | 20/20 | 59 |
| Saliva osmolarity | 20/20 | 58 |
| Serum osmolality | 17/20 | 30 |

*Measurement availability refers to the number of participants with available data and the total number of measurements included in the analyses. Sensor counts are individual morning/midday/evening readings. Comparator counts are distinct participant-day measurements. The 840 sensor readings were averaged into 280 participant-day-site observations: 140 forearm, 77 clavicular region, and 63 leg observations. Body weight, BMI, and circumference measurements included daily body weight, body mass index, upper arm circumference, and calf circumference.*
*Abbreviations: BIA, bioelectrical impedance analysis; BMI, body mass index.*

Repeated bedside measurements were feasible and could be integrated into the inpatient routine. The different numbers of clavicular region and leg measurements reflect the measurement design, as each participant was measured at the forearm and at one additional anatomical site.

### 3.2 Characteristics of spectroscopic tissue water values

Spectroscopic tissue water values showed substantial interindividual variability. Forearm measurements were obtained in all participants and were therefore used as the primary measurement site for association analyses.

Model-based spectroscopic tissue water values by measurement site are shown in Fig. 2.

**Figure 2.**
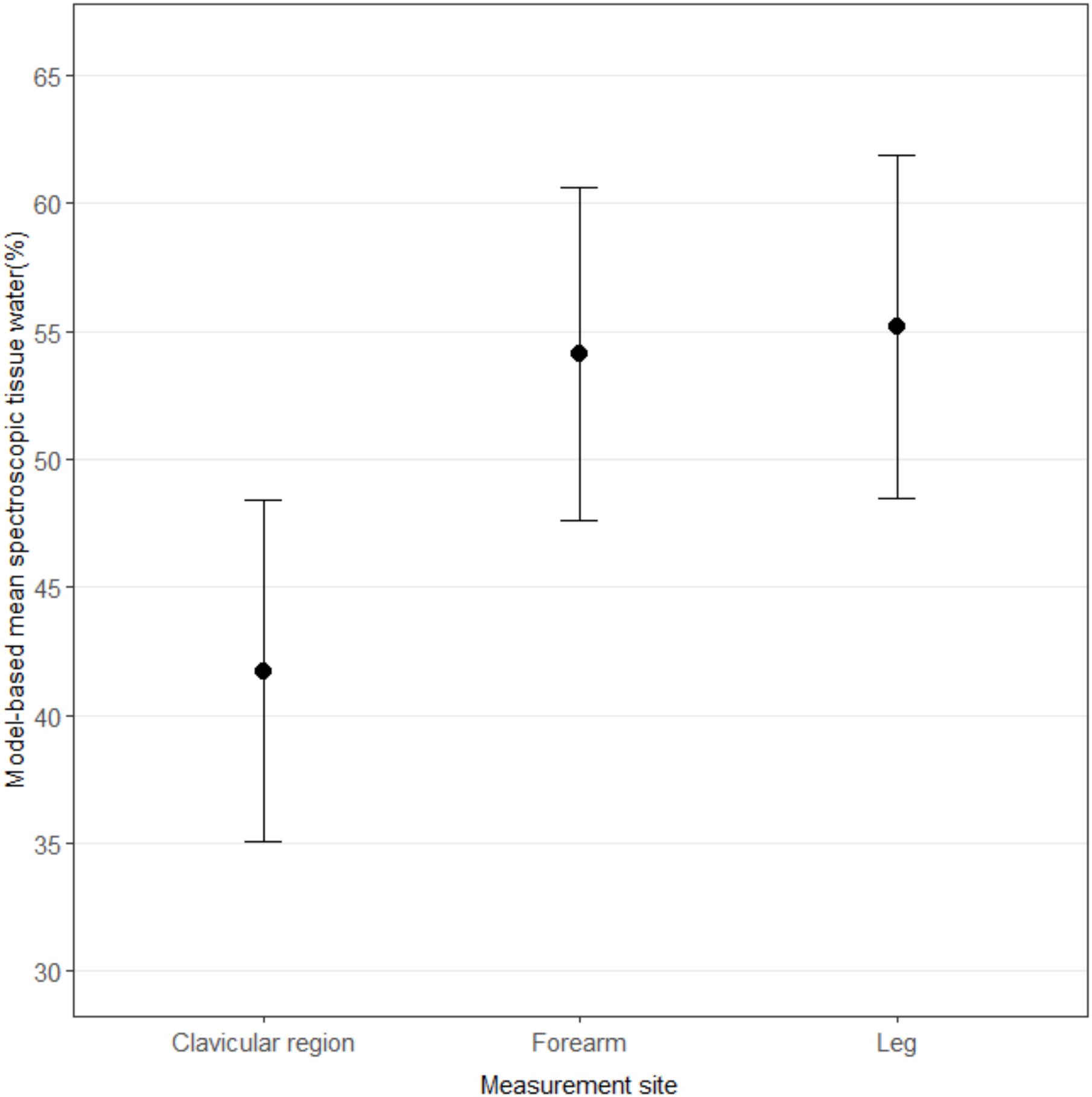
Model-based spectroscopic tissue water by measurement site. Points indicate estimated marginal means of spectroscopic tissue water values from a mixed-effects model including measurement site and study day; error bars indicate 95% confidence intervals.

Across participant-day-site means, pooled c_wat values were 35.0 ± 15.8% at the clavicular region, 54.1 ± 14.7% at the forearm, and 63.4 ± 10.2% at the leg. Model-based comparisons on the logit(c_wat) scale showed lower values at the clavicular region than at the forearm (estimate −0.590, 95% CI −0.715 to −0.466) and leg (estimate −0.643, 95% CI −0.827 to −0.458). No significant difference was observed between the leg and forearm (estimate 0.052, 95% CI −0.085 to 0.190). No significant overall left–right difference was observed after adjustment for measurement site (estimate 0.197, 95% CI −0.113 to 0.507).

Over the seven-day observation period, individual trajectories showed moderate within-person fluctuations but no uniform temporal trend across the study population. In the pooled descriptive analysis, mean values decreased from T0 to T2 and remained largely stable thereafter, with broadly overlapping confidence intervals. No relevant daytime pattern was observed when measurements were compared between morning, midday, and evening. Descriptively, men showed higher spectroscopic tissue water values than women throughout the observation period; however, these findings should be interpreted cautiously because of the study design and small sample size.

Descriptive analyses of group-level change suggested site-specific differences. At T6, the leg showed the largest negative standardized response mean (SRM = −0.593; n = 9), whereas forearm values showed almost no average change (SRM = −0.005; n = 20). Detailed standardized response means are provided in Supplementary Table 3.

### 3.3 Associations with comparison parameters

In Spearman correlation analyses of forearm measurements, spectroscopic tissue water values showed inverse correlations with body weight (rho = −0.665), upper arm circumference (rho = −0.777), and calf circumference (rho = −0.666). A positive correlation was observed with total body water expressed as percentage of body weight (rho = 0.636), while a weaker positive correlation was observed with the Cava Index (rho = 0.379). In contrast, serum osmolality and saliva osmolarity showed small correlation estimates with wide confidence intervals for forearm spectroscopic tissue water values. Spearman correlations by measurement site are provided in Supplementary Table 2.

Adjusted within- and between-person associations with forearm spectroscopic tissue water values are shown in Fig. 3.

**Figure 3.**
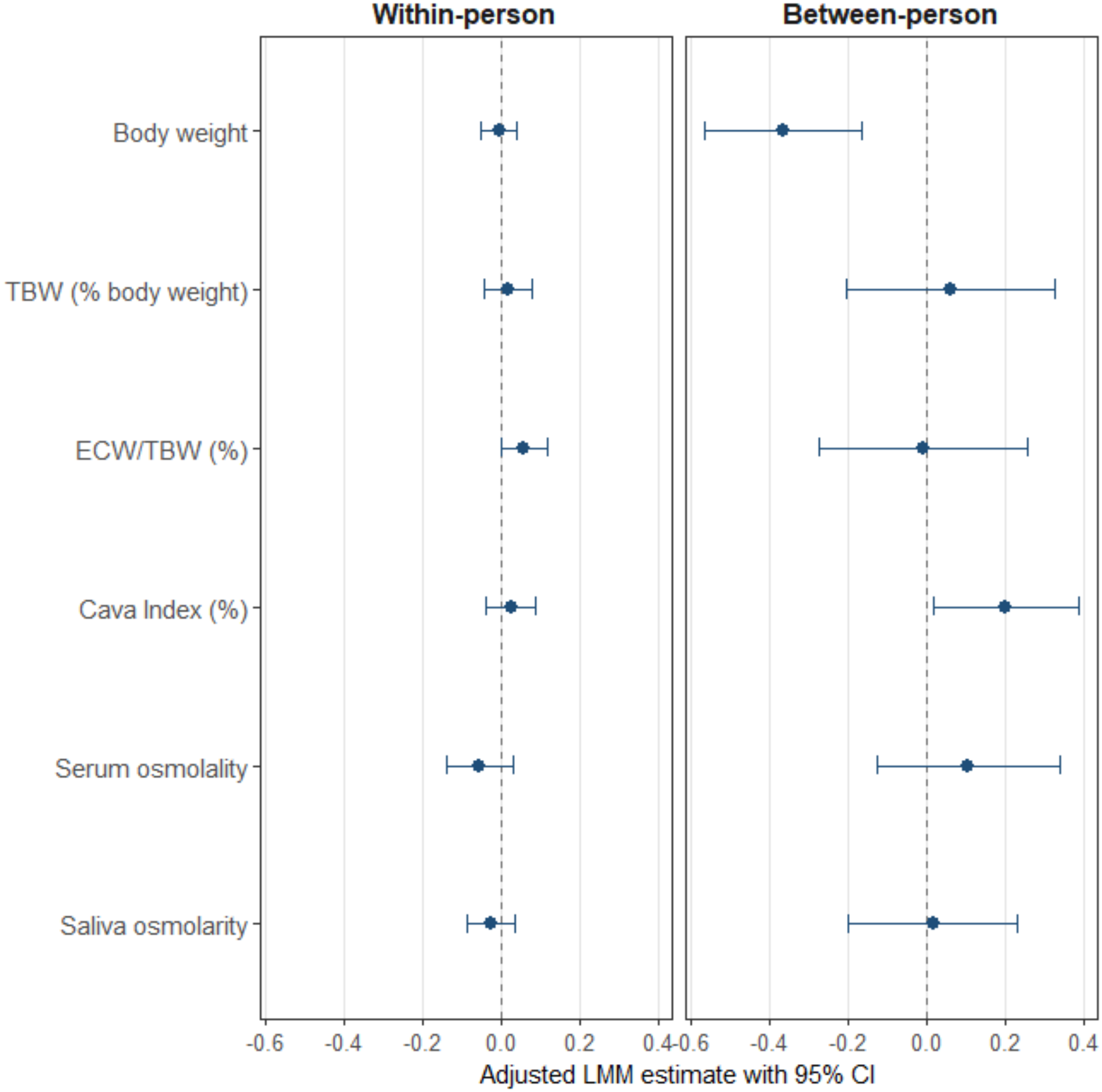
Adjusted associations between comparison parameters and forearm spectroscopic tissue water values. Forest plot of adjusted linear mixed-effects model estimates with 95% confidence intervals. Repeatedly measured comparison parameters were separated into within-person effects and between-person effects. Models were adjusted for sex, Clinical Frailty Scale score, and body mass index where applicable. Abbreviations: BMI, body mass index; CFS, Clinical Frailty Scale; ECW/TBW, extracellular-to-total body water ratio; LMM, linear mixed-effects model; TBW, total body water.

Linear mixed-effects models were used to distinguish within-person changes from between-person differences. In adjusted models, within-person changes in comparison parameters were not consistently associated with forearm spectroscopic tissue water values. A positive but imprecise within-person estimate was observed for ECW/TBW (%) (estimate 0.057, 95% CI −0.001 to 0.116, p = 0.055). For serum osmolality, the within-person estimate was −0.055 (95% CI −0.140 to 0.030, p = 0.186). Within-person estimates for body weight, total body water, Cava Index and saliva osmolarity also had confidence intervals including the zero.

Between-person associations were more pronounced. In adjusted models, higher body weight was associated with lower forearm spectroscopic tissue water values (estimate −0.365, 95% CI −0.565 to −0.165, p = 0.001). A higher Cava Index was associated with higher forearm spectroscopic tissue water values (estimate 0.200, 95% CI 0.016 to 0.385, p = 0.035). For serum osmolality, no clear between-person association was observed (estimate 0.107, 95% CI −0.127 to 0.340, p = 0.343). Between-person associations with total body water, ECW/TBW (%), and saliva osmolarity were not statistically significant after adjustment.

In models without clinical covariate adjustment, between-person associations were observed for body weight, total body water expressed as a percentage of body weight, Cava Index, and upper arm circumference. The association with relative total body water was attenuated after adjustment. Selected mixed-effects model results are provided in Supplementary Table 1.

Exploratory change analyses did not show consistent relationships between changes in comparison parameters and changes in forearm spectroscopic tissue water values. An inverse association was observed for changes in serum osmolality (estimate −0.111, 95% CI −0.202 to −0.020, p = 0.041), based on nine change pairs from six participants.

## 4 Discussion

Spectroscopic tissue water values showed substantial interindividual and regional variability, while associations with established comparison parameters were heterogeneous. Overall, the results suggest that the measurement reflects local tissue water rather than systemic hydration status as captured by conventional clinical or laboratory parameters.

The underlying measurement principle is important for interpreting these findings. The spectroscopic system is applied to the skin and has a limited penetration depth [11, 12]. Therefore, the detected signal is likely to originate predominantly from a local tissue volume including cutaneous and subcutaneous compartments, with possible contributions from deeper tissue depending on local anatomy and measurement conditions [11, 12]. Accordingly, the derived tissue water value should be understood as a local measurement rather than as a direct estimate of total body water or intravascular volume [16].

This interpretation is consistent with the substantial interindividual variability and the observed associations with body composition. Higher body mass index was associated with lower spectroscopic tissue water values, suggesting that tissue composition influences the measurement signal. In patients with lower body mass index and thinner subcutaneous tissue, deeper water-rich structures such as muscle may contribute more strongly to the detected signal. Conversely, in patients with higher body mass index, a greater contribution from subcutaneous adipose tissue, which contains less water than muscle, may result in lower measured values [12, 17]. Sex-related differences may similarly reflect differences in body composition between women and men [18].

Regional differences are also compatible with local tissue and measurement-condition effects. Values at the clavicular region were lower than those at the forearm and leg, potentially reflecting differences in tissue composition, anatomical structures, and measurement conditions. In contrast, measurement time appeared less relevant, as no pronounced daytime pattern was observed. The mixed-effects models also indicated that associations with comparison parameters were primarily driven by differences between participants rather than short-term changes within individuals.

The choice of measurement site may therefore be important for future clinical applications. The forearm proved practical and accessible in all participants, making it a potential site for standardized repeated measurements. Leg measurements showed the largest standardized changes over time and may be particularly relevant when peripheral edema or local fluid shifts are of interest. However, compression therapy, wounds, and positioning requirements may complicate measurements at this site. The clavicular region showed systematically lower values and may be less suitable for standardized routine measurements because of local anatomical and measurement-related factors. Further investigations are needed to determine whether particular anatomical sites offer clinically meaningful advantages.

The heterogeneous associations with conventional comparison parameters are also consistent with the different physiological compartments assessed by these methods. Serum and saliva osmolarity provide information about osmotic conditions but do not directly quantify local tissue water [13, 17, 22]. Similarly, ultrasound assessment of the inferior vena cava primarily addresses intravascular filling conditions and therefore measures a different aspect of fluid status [16, 19]. Bioelectrical impedance analysis estimates body water compartments and may be conceptually more closely related to spectroscopic tissue water measurement, particularly through its estimates of extracellular water [4, 15]. However, the observed associations were not consistent across all parameters or statistical models and may have been influenced by body composition and local tissue characteristics [11, 12, 24]. The predominance of between-person associations further suggests that patient-related characteristics contribute substantially to these relationships. The absence of consistent within-person associations leaves uncertain whether spectroscopic measurements can reliably track clinically relevant changes in hydration or volume status.

The geriatric inpatient population represents both a challenge and a clinically relevant target group for spectroscopic tissue water measurement [17, 22]. Heterogeneity in body composition, frailty, comorbidity, edema, and medication use complicates the interpretation and standardization of measurements. Dehydration and fluid overload may coexist or change dynamically during treatment [2, 6, 16, 22]. A non-invasive, repeatable bedside method providing additional information about local tissue water could therefore be valuable in selected clinical situations, particularly when peripheral fluid changes are relevant. However, the present findings do not establish its clinical utility or a role in clinical decision-making. Spectroscopic tissue water measurement should therefore be considered complementary to established clinical, laboratory, and ultrasound-based assessments [3, 11, 12].

Several limitations need to be considered. First, this single-center feasibility study included 20 participants, limiting statistical precision and generalizability. Data availability differed between anatomical sites, as forearm measurements were obtained in all participants, whereas each participant was assessed at only one additional site, either the clavicular region or the leg. These differences limit direct comparisons between measurement sites and may have introduced selection bias.

Second, methodological and technical factors may have influenced the measurements. Although measurements followed a predefined protocol, interrater and test–retest reliability were not formally assessed. The prototype required wired operation and trained personnel, limiting its direct transferability to routine clinical practice. Furthermore, averaging the three daily measurements may have obscured within-day changes and did not ensure exact temporal alignment with comparator measurements.

Third, the limited number of independent participants and small site-specific subgroups restricted statistical precision and increased the potential influence of collinearity and individual observations. Models examining anatomical site, body side, and BMI showed singular random-effects fits. Their covariance assumptions require careful assessment, particularly regarding repeated observations within the same participant-site combination.

Finally, the initial technical failure and early transfers among enrolled participants also need to be considered when evaluating feasibility. Measurement completion alone does not establish patient acceptability, staff burden, or safety. Furthermore, the absence of a universally accepted gold standard for hydration and volume status assessment limits the interpretation of associations with conventional comparison parameters [13, 22]. The present study did not establish diagnostic thresholds, agreement with an independent reference measure of local tissue water, or clinically meaningful responsiveness. However, the standardized response mean alone cannot establish responsiveness, as opposing individual changes may result in an SRM near zero even when substantial changes occur within participants.

Future studies should systematically investigate the influence of body composition, tissue thickness, edema, skin characteristics, perfusion, and anatomical measurement site on spectroscopic tissue water values [11, 12]. Larger cohorts and standardized measurement procedures are needed to evaluate reproducibility, within-person responsiveness, and clinical relevance [3, 11, 12]. Future studies should also incorporate clinically meaningful endpoints to determine whether spectroscopic tissue water measurement can support clinical decision-making.

Further technical development toward a smaller, wireless, and easier-to-use measurement system may facilitate broader clinical application [3, 23]. In the longer term, integration into digital monitoring systems with automated alerts for relevant changes may be conceivable, provided that clinical validity and utility are demonstrated in subsequent studies [3, 11, 23].

## 5 Conclusion

Repeated bedside spectroscopic measurements of local tissue water were feasible in the analyzed geriatric inpatient cohort. The measured values showed substantial interindividual and regional variability. The findings suggest that spectroscopic measurements reflect local tissue water rather than systemic hydration or volume status alone. Associations with body-composition-related parameters were physiologically plausible, whereas associations with osmotic and ultrasound-derived markers were less consistent. Spectroscopic tissue water measurement may provide complementary information in complex geriatric volume situations, but its clinical utility remains to be established. Larger, standardized studies and further technical development are needed to evaluate reproducibility, responsiveness, clinical utility, and applicability in routine or out-of-hospital care.

## Declarations

### Funding

This work was conducted within the AquaHumana project, funded by the German Federal Ministry of Research, Technology and Space (Bundesministerium für Forschung, Technologie und Raumfahrt, BMFTR, grant number 13GW0392A). The Institute for Geriatric Research was involved as a subcontractor of Libify Technologies GmbH (one of the AquaHumana project partners).

### Conflict of interests

The authors declare no financial conflicts of interest.

### Ethics approval

Ethical approval was obtained from the Ethics Committee of Ulm University, Germany (approval number 111/24). A positive ethics vote was granted on 25 June 2024.

### Consent to participate

Written informed consent was obtained from all participants prior to study inclusion.

### Data availability

The datasets generated and analyzed during the current study are not publicly available due to ethical and data protection restrictions but may be available from the corresponding author upon reasonable request and subject to institutional and ethical approval.

### Use of artificial intelligence-assisted tools

ChatGPT (OpenAI) was used to support language editing, structuring, and consistency checks. The authors critically reviewed all AI-assisted output and take full responsibility for the final manuscript.

### Author contributions

BK, MD, and SB conceived and designed the study. BK, SB, and VH recruited participants and collected the data. OF, MW, SS, FW and AK contributed to the technical development, implementation and methodological support of the spectroscopic measurement system. BK, OF, and FMV performed the data processing and statistical analyses. BK drafted the manuscript. All authors interpreted the results, critically revised the manuscript, and approved the final version.

## Acknowledgements

The authors thank Pascal Schmidt from Libify Technologies GmbH for project-related support within the AquaHumana project, and INSION GmbH and the Institute for Laser Technologies in Medicine and Metrology for their collaboration.

## Notes

### Competing Interest Statement

The authors have declared no competing interest.

### Clinical Trial

DRKS00034661

### Author Declarations

The Ethics Committee of Ulm University, Germany, granted ethical approval for this study (approval number 111/24) on 25 June 2024.

