## Supplemental Data 1 for "Non-invasive spectroscopic measurement of local tissue water in geriatric inpatients: a feasibility study"

### Supplementary material

*Supplementary Table 1. Linear mixed-effects models for selected comparison parameters and forearm spectroscopic tissue water values.*

| Parameter | Model | Effect | n | N | β | 95% CI | p-value |
|---|---|---|---|---|---|---|---|
| Body weight | Unadjusted | Within-person | 20 | 140 | −0.007 | −0.052 to 0.038 | 0.767 |
| Body weight | Unadjusted | Between-person | 20 | 140 | −0.385 | −0.614 to −0.156 | 0.002 |
| Body weight | Adjusted | Within-person | 20 | 140 | −0.007 | −0.052 to 0.038 | 0.767 |
| Body weight | Adjusted | Between-person | 20 | 140 | −0.365 | −0.565 to −0.165 | 0.001 |
| TBW, % body weight | Unadjusted | Within-person | 20 | 60 | 0.017 | −0.046 to 0.079 | 0.586 |
| TBW, % body weight | Unadjusted | Between-person | 20 | 60 | 0.327 | 0.071 to 0.583 | 0.015 |
| TBW, % body weight | Adjusted | Within-person | 20 | 60 | 0.017 | −0.046 to 0.079 | 0.586 |
| TBW, % body weight | Adjusted | Between-person | 20 | 60 | 0.061 | −0.203 to 0.326 | 0.628 |
| ECW/TBW, % | Unadjusted | Within-person | 20 | 60 | 0.057 | −0.001 to 0.116 | 0.055 |
| ECW/TBW, % | Unadjusted | Between-person | 20 | 60 | 0.207 | −0.078 to 0.492 | 0.145 |
| ECW/TBW, % | Adjusted | Within-person | 20 | 60 | 0.057 | −0.001 to 0.116 | 0.055 |
| ECW/TBW, % | Adjusted | Between-person | 20 | 60 | −0.007 | −0.273 to 0.258 | 0.953 |
| Serum osmolality | Unadjusted | Within-person | 17 | 30 | −0.053 | −0.139 to 0.034 | 0.208 |
| Serum osmolality | Unadjusted | Between-person | 17 | 30 | 0.072 | −0.234 to 0.379 | 0.623 |
| Serum osmolality | Adjusted | Within-person | 17 | 30 | −0.055 | −0.140 to 0.030 | 0.186 |
| Serum osmolality | Adjusted | Between-person | 17 | 30 | 0.107 | −0.127 to 0.340 | 0.343 |
| Saliva osmolarity | Unadjusted | Within-person | 20 | 58 | −0.026 | −0.086 to 0.034 | 0.388 |
| Saliva osmolarity | Unadjusted | Between-person | 20 | 58 | 0.114 | −0.178 to 0.405 | 0.423 |
| Saliva osmolarity | Adjusted | Within-person | 20 | 58 | −0.026 | −0.086 to 0.034 | 0.388 |
| Saliva osmolarity | Adjusted | Between-person | 20 | 58 | 0.016 | −0.200 to 0.232 | 0.874 |

| | | | | | | | |
|---|---|---|---|---|---|---|---|
| Cava Index | Unadjusted | Within-person | 20 | 59 | 0.024 | −0.038 to 0.086 | 0.438 |
| Cava Index | Unadjusted | Between-person | 20 | 59 | 0.286 | 0.019 to 0.553 | 0.037 |
| Cava Index | Adjusted | Within-person | 20 | 59 | 0.024 | -0.038 to 0.086 | 0.436 |
| Cava Index | Adjusted | Between-person | 20 | 59 | 0.200 | 0.016 to 0.385 | 0.035 |
| Upper arm circumference | Unadjusted | Within-person | 20 | 140 | 0.013 | -0.022 to 0.048 | 0.467 |
| Upper arm circumference | Unadjusted | Between-person | 20 | 140 | -0.479 | -0.659 to -0.299 | <0.001 |

Linear mixed-effects models were used to examine associations between selected comparison parameters and logit-transformed forearm spectroscopic tissue water values. Repeatedly measured comparison parameters were separated into within-person and between-person effects where applicable. Unadjusted models included study day but no additional clinical covariates. Adjusted models included sex, Clinical Frailty Scale, and body mass index where appropriate. Upper arm circumference was included only in unadjusted models because of its close relationship with body mass index.

Abbreviations: BMI, body mass index; CFS, Clinical Frailty Scale; CI, confidence interval; ECW, extracellular water; LMM, linear mixed-effects model; n, number of participants; N, number of matched participant-day observations; TBW, total body water.

*Supplementary Table 2. **Spearman correlations between spectroscopic tissue water values and comparison parameters by measurement site**.*

| Measurement site | Parameter | n | N | Spearman’s ρ | 95-% CI |
|---|---|---|---|---|---|
| Forearm | Body weight | 20 | 140 | −0.665 | −0.832 to −0.340 |
| Forearm | TBW, % body weight | 20 | 60 | 0.636 | 0.284 to 0.803 |
| Forearm | TBW, L | 20 | 60 | −0.382 | −0.659 to 0.021 |
| Forearm | ECW/TBW, % | 20 | 60 | 0.323 | −0.045 to 0.637 |
| Forearm | ECW, L | 20 | 60 | −0.167 | −0.501 to 0.253 |
| Forearm | Serum osmolality | 17 | 30 | 0.101 | −0.498 to 0.509 |
| Forearm | Saliva osmolarity | 20 | 58 | 0.085 | −0.282 to 0.432 |

| Measurement site | Parameter | n | N | Spearman’s ρ | 95-% CI |
| --- | --- | --- | --- | --- | --- |
| Forearm | Cava Index | 20 | 59 | 0.379 | 0.021 to 0.615 |
| Forearm | Upper arm circumference | 20 | 140 | −0.777 | −0.869 to −0.537 |
| Forearm | Calf circumference | 20 | 140 | −0.666 | −0.814 to −0.360 |
| Clavicular region | Body weight | 11 | 77 | −0.523 | −0.838 to −0.003 |
| Clavicular region | TBW, % body weight | 11 | 33 | 0.805 | 0.529 to 0.849 |
| Clavicular region | TBW, L | 11 | 33 | 0.070 | −0.366 to 0.618 |
| Clavicular region | ECW/TBW, % | 11 | 33 | 0.537 | 0.140 to 0.702 |
| Clavicular region | ECW, L | 11 | 33 | 0.439 | −0.070 to 0.725 |
| Clavicular region | Serum osmolality | 9 | 13 | −0.027 | −0.710 to 0.640 |
| Clavicular region | Saliva osmolarity | 11 | 31 | −0.163 | −0.648 to 0.386 |
| Clavicular region | Cava Index | 11 | 32 | −0.122 | −0.477 to 0.342 |
| Clavicular region | Upper arm circumference | 11 | 77 | −0.779 | −0.907 to −0.379 |
| Clavicular region | Calf circumference | 11 | 77 | −0.283 | −0.755 to 0.355 |
| Leg | Body weight | 9 | 63 | −0.461 | −0.626 to 0.002 |
| Leg | TBW, % body weight | 9 | 27 | 0.435 | 0.120 to 0.677 |
| Leg | TBW, L | 9 | 27 | −0.400 | −0.629 to 0.089 |
| Leg | ECW/TBW, % | 9 | 27 | 0.176 | −0.240 to 0.546 |
| Leg | ECW, L | 9 | 27 | −0.325 | −0.577 to 0.194 |
| Leg | Serum osmolality | 8 | 17 | 0.232 | −0.354 to 0.668 |
| Leg | Saliva osmolarity | 9 | 27 | 0.330 | −0.020 to 0.616 |
| Leg | Cava Index | 9 | 27 | 0.013 | −0.383 to 0.372 |
| Leg | Upper arm circumference | 9 | 63 | −0.508 | −0.758 to −0.054 |
| Leg | Calf circumference | 9 | 63 | −0.397 | −0.687 to 0.094 |

Spearman’s rho values are shown with 95% confidence intervals. Correlations were calculated exploratively and should be interpreted cautiously because repeated measurements within participants were included. TBW, % body weight refers to total body water relative to body weight. ECW/TBW, % refers to extracellular water as percentage of total body water.

Abbreviations: CI, confidence interval; ECW, extracellular water; n, number of participants; N, number of matched participant-day observations; TBW, total body water.

*Supplementary Table 3. **Standardized response means of logit-transformed spectroscopic tissue water values by measurement site.***

| Measurement site | Study day | n | SRM, logit scale |
| --- | --- | --- | --- |
| Forearm | T3 | 20 | −0.251 |
| Forearm | T6 | 20 | −0.005 |
| Clavicular region | T3 | 11 | −0.131 |
| Clavicular region | T6 | 11 | 0.200 |
| Leg | T3 | 9 | −0.318 |
| Leg | T6 | 9 | −0.593 |

Standardized response means (SRMs) were calculated as the mean within-participant change from baseline (T0) divided by the standard deviation of those changes, using logit-transformed tissue water values. Negative values indicate a decrease and positive values indicate an increase relative to baseline.

Abbreviations: n, number of participants; SRM, standardized response mean; T, study day.
